# Salience Network Anatomical and Functional Markers Jointly Associated with Autism Spectrum Disorder

**DOI:** 10.64898/2026.12.21.26371137

**Authors:** Ram Sapkota, Saba Ishrat, Hoang Nam Le, Bahram Yaghooti, Ganesh B Chand

## Abstract

**Background and Purpose:** Autism spectrum disorder (ASD) is a neurodevelopmental disorder characterized by difficulties in social communication and restricted and repetitive behaviors. The salience network (SN), comprising the bilateral anterior cingulate cortex and anterior insula, plays an important role in emotional regulation and social behavior. This study investigated the joint contributions of structural and functional SN characteristics to ASD symptom severity.

**Methods:** Regional volumes from structural MRI (sMRI) and functional connectivity from resting-state functional MRI (rs-fMRI) were obtained using data from the Autism Brain Imaging Data Exchange II. Covariate-adjusted group comparisons and partial correlation analyses were performed. Various multimodal fusion approaches were evaluated for predicting Autism Diagnostic Observation Schedule, Second Edition (ADOS-2) severity, followed by feature contribution analysis.

**Results:** Left anterior insula volume and left anterior cingulate cortex–right anterior insula connectivity exhibited the strongest associations with diagnostic status within their respective modalities. Right anterior insula volume and left anterior cingulate cortex–right anterior insula connectivity exhibited the strongest correlations with ADOS-2 severity. Canonical correlation analysis combined with Lasso regression achieved the highest averaged out-of-fold test correlation. Feature contribution analysis identified left anterior insula volume and left anterior cingulate cortex–right anterior insula connectivity as the most prominent predictors within their respective modalities.

**Conclusions:** These findings highlight the potential relevance of anterior insular morphology and anterior cingulate–insular functional connectivity to ASD symptom severity and demonstrate the potential of multimodal neuroimaging fusion for investigating their joint predictive contributions.

## 1 Introduction

Autism spectrum disorder (ASD) is a complex neurodevelopmental disorder characterized primarily by disruptions in social communication and the presence of restricted and repetitive behaviors (1; 2; 3). ASD may lasts throughout the life and its symptoms and severity also vary among the patients (4; 3). The World Health Organization (WHO) estimates the global prevalence of autism among children to be approximately 0.76%, with higher prevalence reported in developed countries (5; 6). According to the Centers for Disease Control and Prevention’s (CDC) latest Autism and Developmental Disabilities Monitoring (ADDM) Network report published on April 17, 2025, approximately 1 in 31 children aged 8 years were identified with ASD across 16 surveillance sites in the United States in 2022 (7). Therefore, ASD has emerged as a significant public health concern globally and identifying neuroanatomical and neurofunctional characteristics associated with this disorder remains an important area of investigation.

Normal brain functioning involves the coordinated activities of multiple brain regions (8; 9; 10; 11). The brain regions—right anterior insula (R AI), left anterior insula (L AI), right anterior cingulate cortex (R ACC), and left ACC (L ACC)—form a network often referred to as the salience network (SN) (12; 13; 14; 15; 16). The SN regions play crucial roles in normal brain mechanisms (17; 18; 19; 20; 21; 22; 23), AI regions of SN are involved in coordinating activities, including reorientation of attention (24) and switching between cognitive resources (25). ACC is primarily involved in increased cognitive controls and conflict monitoring (26) and regulates neural activities in association with AI regions (21). SN plays a pivotal role in detecting and prioritizing emotionally salient, novel, and behaviorally relevant stimuli by directing attentional resources (27). The SN is also strongly implicated in the processing of both physical (28; 29) and socioemotional pain, such as social rejection (30). SN regions have been formerly explained in terms of unique cyto-architecture that they contain a special type of neurons named von Economo neurons (15; 16; 31; 32), suggesting the potential unique and interesting role of SN in the brain processes.

Alterations in SN organization have been implicated in ASD, particularly in relation to social communication, attention, and behavioral regulation (33; 25). Investigating the underlying structural and functional alterations within the SN regions may provide insights into the neurobiological mechanisms associated with ASD. Previous studies have reported atypical regional morphology and functional connectivity in ASD using structural or functional MRI (34; 35; 36; 37; 38; 39). However, these studies have predominantly employed univariate approaches that examine individual brain regions or functional connections in isolation (40; 41; 42; 43; 44; 45). Although such approaches provide valuable insights into region- or connection-specific alterations, they are limited in their ability to capture the complex interrelationships among structural and functional brain characteristics that may collectively contribute to ASD phenotypes, including severity scores. Therefore, integrating structural and functional neuroimaging features within a multimodal data fusion framework may provide a more comprehensive understanding of their joint contributions to ASD symptom severity.

In this study, we investigated the multimodal fusion of structural and functional SN features to understand their joint contributions to ASD symptom severity. We hypothesized that the structural and functional characteristics of the SN would differ between ASD and healthy control (HC) participants. To test this hypothesis, we examined covariate-adjusted structural and functional differences between ASD and HC participants. We also investigated the associations between individual imaging features and ASD severity scores. Subsequently, we implemented and evaluated various multimodal data fusion approaches, including early fusion and multiview representation-based fusion, for the prediction of ASD severity measures. Furthermore, we examined the relative contributions of individual structural and functional imaging features within the multimodal predictive framework.

## 2 Materials and Methods

### 2.1 Participants and Data

The Autism Brain Imaging Data Exchange (ABIDE) initiative is an open-access neuroimaging repository that aggregates structural and functional brain imaging data collected from research institutions worldwide to facilitate investigations into the neural basis of ASD (46). In this study, we utilized structural magnetic resonance imaging (sMRI) and resting-state functional magnetic resonance imaging (rs-fMRI) data from ABIDE II, specifically from two acquisition sites: New York University (NYU) and San Diego State University (SDSU). The study was conducted in accordance with the ethical principles of the Declaration of Helsinki. The study protocol was reviewed and approved by the Institutional Review Board (IRB) of these data acquisition institutions and shared in the open access ABIDE initiative. Written informed consent was obtained from all participants prior to enrollment. The dataset comprised 115 participants with available T1-weighted structural MRI (sMRI), resting-state functional MRI (rs-fMRI), and demographic information. Of these participants, 60 were diagnosed with ASD and 55 were HC. The primary outcome measure was the Autism Diagnostic Observation Schedule, Second Edition (ADOS-2) severity score, which is a gold-standard measure of ASD symptoms and was available only for participants with ASD. Accordingly, the prediction analyses were restricted to the 60 participants with ASD who met the inclusion criteria, comprising 49 males and 11 females. Age, sex, and imaging site were included as covariates in the analyses.

### 2.2 Data Preprocessing

T1-weighted sMRI images were segmented into 145 anatomical regions of interest (ROIs) using the Multi-atlas region Segmentation utilizing Ensembles of registration algorithms and parameters with Locally Optimal Atlas Selection (MUSE) framework (46). The MUSE preprocessing pipeline included image reorientation to the left-posterior-superior (LPS) coordinate system, bias field correction, skull stripping, a second bias field correction, and anatomical parcellation. From the MUSE-parcellated regions, four ROIs corresponding to the SN were selected, and their regional volumes were extracted for subsequent analysis.

Resting-state blood oxygen level-dependent (BOLD) fMRI scans were preprocessed using Statistical Parametric Mapping (SPM12; Wellcome Centre for Human Neuroimaging, UK; https://www.fil.ion.ucl.ac.uk/spm/software/spm12/). The preprocessing steps included motion correction, co-registration to individual T1-weighted anatomical images, normalization to Montreal Neurological Institute (MNI) space, and spatial smoothing using a 6-mm isotropic Gaussian kernel (10; 47). Following preprocessing, mean BOLD time series were extracted from each of the four SN regions of interest (ROIs). Pairwise Pearson correlation coefficients were computed between the regional time series to construct a 4 × 4 functional connectivity matrix for each participant. The six unique functional connectivity features were subsequently extracted from the upper triangular portion of the matrix, excluding the diagonal elements, for further analysis.

### 2.3 Multimodal Fusion of sMRI and fMRI for ADOS-2 Severity Prediction

We integrated sMRI regional volumetric features and fMRI connectivity features using various fusion strategies for the prediction of ADOS-2 severity scores. These approaches were categorized into two main groups: (i) Early fusion-based prediction and (ii) Multiview and representation-based fusion methods. In the early fusion approach, sMRI-derived regional volumetric features and fMRI-derived functional connectivity features were concatenated with demographic covariates, including age, sex, and imaging site, to construct a unified feature representation. The resulting feature vector was subsequently used as input to regression models for predicting ADOS-2 severity scores. The early fused representation were used for regression using several regression models such as Ordinary Least Square (OLS), Ridge, Lasso, Elastic Net, Support Vector Regressor (SVR), Random Forest and Gradient Boosting. In addition to early fusion, we investigated several multiview and representation-based fusion techniques to integrate complementary information from sMRI and fMRI modalities. These approaches were designed to capture shared representations, modality-specific contributions, and potential interactions between structural and functional imaging features. The resulting fused representations were subsequently used to predict ADOS-2 severity scores. The evaluated methods included standard Canonical Correlation Analysis (CCA) with Lasso regression, CCA with Ridge regression, Partial Least Squares (PLS) with Ridge regression, Multi-Kernel Ridge regression and Multiview Factor Analysis with Ridge regression.

### 2.4 Data Representation for Fusion

Let 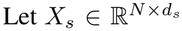 and 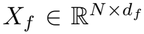 represent the structural and functional imaging feature matrices, respectively, where *N* = 60 denotes the number of participants, *d*_*s*_ = 4 denotes the number of structural imaging features, and *d*_*f*_ = 6 denotes the number of functional imaging features. 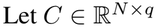 denote the covariate matrix where *q* = 3 (age, sex and site) and *y* ∈ R^*N* ×1^ represent the ADOS-2 severity scores. The multimodal prediction framework can be generally formulated as

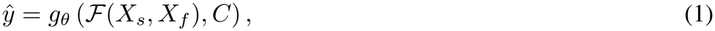

where *F*(·) represents the multimodal fusion operation, *g*_*θ*_(·) denotes the prediction model parameterized by *θ*, and **ŷ** represents the predicted ADOS-2 severity scores.

### 2.5 Early Fusion of sMRI and fMRI features

In the early fusion, we concatenate the sMRI features, fMRI features and covariates at the input level to construct a unified feature representation:

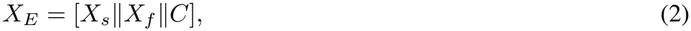

where ∥ denotes feature-wise concatenation. The resulting feature matrix is subsequently provided to linear and nonlinear regression models to predict ADOS-2 severity scores:

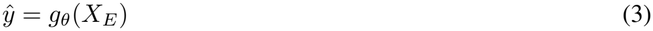

Seven regression algorithms were investigated to capture both linear and nonlinear associations between multimodal imaging features and ADOS-2 severity.

#### 2.5.1 Linear and regularized regression models

We implemented OLS, ridge, lasso and elastic net separately for the prediction. For the representation equation (4) is the unified objective function.

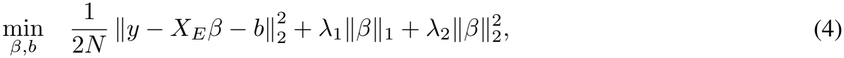

where ***β*** represents the regression coefficients, *b* denotes the intercept, and *λ*_1_ and *λ*_2_ control the contributions of the *l*_1_ and *l*_2_ regularization terms, respectively.

#### 2.5.2 Nonlinear regression models

We further implemented the SVR, random forest and gradient boosting to employ the non-linear relationship during the prediction. The SVR prediction function is given in equation (5), and we use the kernel to capture the non-linear relationships.

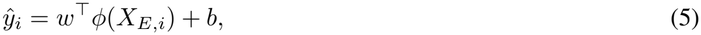

where *ϕ*(·) denotes a feature-space transformation.

Next, random forest averages the prediction of individual decision tree for the final prediction (48). The prediction equation is:

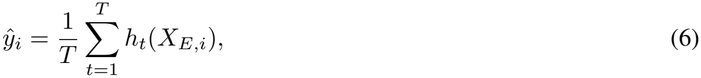

where *T* denotes the number of trees and *h*_*t*_(·) represents the prediction of the *t*-th decision tree.

Furthermore, gradient boosting sequentially fits weak learners to improve predictive performance by reducing the errors of the preceding ensemble (49). The final prediction is expressed as

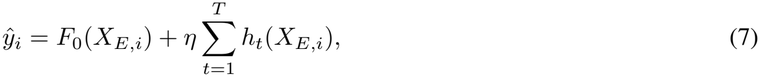

where *F*_0_ denotes the initial prediction, *η* represents the learning rate, and *h*_*t*_(·) denotes the individual regression trees.

### 2.6 Multiview and Representation-Based Fusion

Early fusion of sMRI and fMRI features involves direct feature concatenation, which may fail to explicitly capture modality-specific representations and cross-modal relationships prior to prediction. Therefore, we further investigated the following multimodal fusion approaches to address these limitations.

#### 2.6.1 Standard CCA + Lasso and Standard CCA + Ridge

Canonical correlation analysis (CCA) is a multivariate statistical method for extracting correlated features between two modality datasets. Given our two modality datasets *X*_*s*_ and *X*_*f*_, let 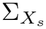 and 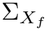 denote their respective covariance matrices, and 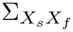 denote their cross-covariance matrix. CCA identifies linear transformations of *X*_*s*_ and *X*_*f*_ such that the latent features, or canonical variates, *X*_*s*_*u* and *X*_*f*_*v* are maximally correlated (50). The standard optimization objective is expressed as

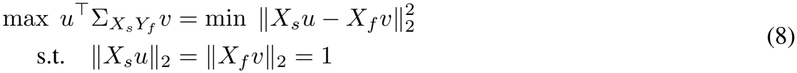

where **u** and **v** denote the canonical weight vectors for the structural and functional imaging features, respectively. The modality-specific canonical representations are obtained as

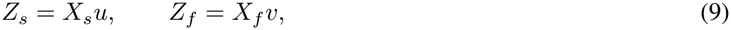

The extracted canonical representations are concatenated with covariates:

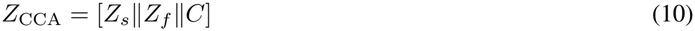

The resulting representation is subsequently provided to Lasso and Ridge regression:

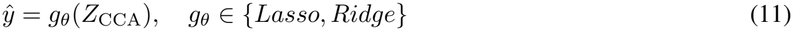

#### 2.4.2 PLS + Ridge

We applied PLS to the two data views. PLS identifies latent representations by maximizing the covariance between the two modalities (51). The optimization objective is expressed as

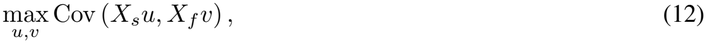

subject to

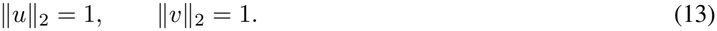

The resulting latent representations are integrated and subsequently provided to Ridge regression:

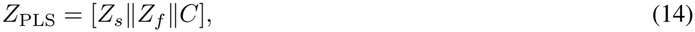

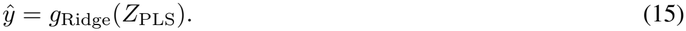

#### 2.6.3 Multi-kernel Ridge regression

Multi-kernel ridge regression integrates multimodal information through modality-specific kernel matrices and captures nonlinear relationships using nonlinear kernel functions (52). The modality-specific kernel matrices are defined as

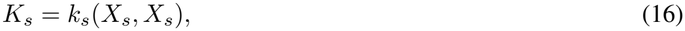

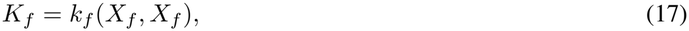

where *k*_*s*_(·, ·) and *k*_*f*_ (·, ·) denote the respective kernel functions.

The multimodal kernel is constructed as a weighted combination of the modality-specific kernels:

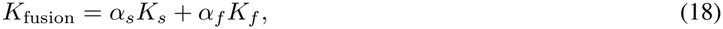

where *α*_*s*_ and *α*_*f*_ represent the contributions of structural and functional imaging modalities, respectively.

#### 2.6.4 Multiview factor analysis-based fusion

Multiview factor analysis is based on finding the shared latent factors across the two modalities (53). It can be expressed as:

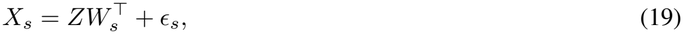

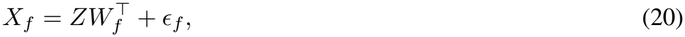

where *Z* ∈ R^*N* ×*d*^ represents the shared latent factor matrix where *d* denotes the number of shared latent factors, *W*_*s*_ and *W*_*f*_ denote modality-specific factor loading matrices, and *ϵ*_*s*_ and *ϵ*_*f*_ represent modality-specific residual variation. The extracted shared latent factors are combined with covariates and provided to Ridge regression:

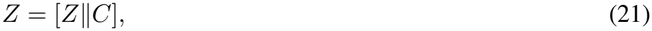

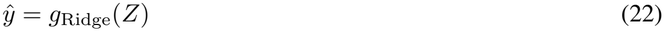

### 2.7 Model Evaluation

Model performance was evaluated using repeated nested five-fold cross-validation with ten repetitions. Pearson correlation coefficients (*r*) between the actual and predicted ADOS-2 severity scores were calculated for the training and testing sets and reported as mean ± standard deviation (SD) across 50 folds. Given the small sample size, we also combined the testing predictions from all five folds to obtain out-of-fold (OOF) predictions for all 60 participants in each repetition. The OOF correlations were reported as mean ± SD across ten repetitions. Furthermore, to reduce the influence of variability arising from different cross-validation partitions, the OOF predictions for each participant were averaged across ten repetitions. Pearson correlation was then calculated between the averaged predictions and the actual ADOS-2 severity scores across all 60 participants. The resulting averaged OOF test *r* was used as the primary metric for model comparison.

### 2.8 Explainability Analysis

To investigate the contributions of SN structural and functional imaging features to ADOS-2 severity prediction, we examined feature-level explainability patterns based on lasso regression coefficients obtained for each of the modalities. We evaluated cross-validation folds by examining coefficient magnitudes and directions. For the CCA–Lasso fusion model, the canonical rotation matrices were used along with the corresponding lasso regression coefficients to obtain the effective coefficients of the original imaging features.

## 3 Experimental Details

A repeated nested five-fold cross-validation with ten repetitions was employed to evaluate model performance. In each outer fold, 80% (n = 48) of the participants were used for training and 20% (n = 12) for testing. Hyperparameters were optimized using four-fold cross-validation within the training set through grid search by minimizing the mean squared error (MSE). Training and testing Pearson’s correlations were averaged across 50 folds, while OOF test correlations were calculated across all 60 participants within each repetition and averaged across ten repetitions.

## 4 Results

### 4.1 SN Structural and Functional Features Across Diagnostic Groups

The neuroanatomy of the SN is shown in **Figure 1**. To characterize structural and functional alterations in the SN associated with ASD, we compared anatomical volumetric and functional connectivity measures between participants with ASD (*n* = 60) and healthy controls (HC) (*n* = 55). **Figures 2** and **3** illustrate the distributions of structural and functional imaging features in SN across the two diagnostic groups, respectively after controlling for age, sex, and imaging site. Positive values in Figures 2 and 3 indicate higher regional volumes and functional connectivity, respectively, in ASD participants compared with HC participants. Among the structural regions, L AI volume was significantly higher in ASD participants than in HC participants (*p* = 0.03). Similar higher volumetric trends in ASD were also observed in L ACC (*p* = 0.06), R AI (*p* = 0.07), and R ACC (*p* = 0.13) but did not reach statistical significance. Among the SN fMRI features, significantly higher functional connectivity was observed in ASD participants for R ACC–L ACC (*p* = 0.02), R ACC–R AI (*p* = 0.03), L ACC–R AI (*p* = 0.01) and L ACC–L AI (*p* = 0.03). A smilalr higher group difference was observed in R ACC–L AI (*p* = 0.06) but bilateral insula R AI–L AI functional connectivity was highly insignificant (*p* = 0.62).

**Figure 1.**
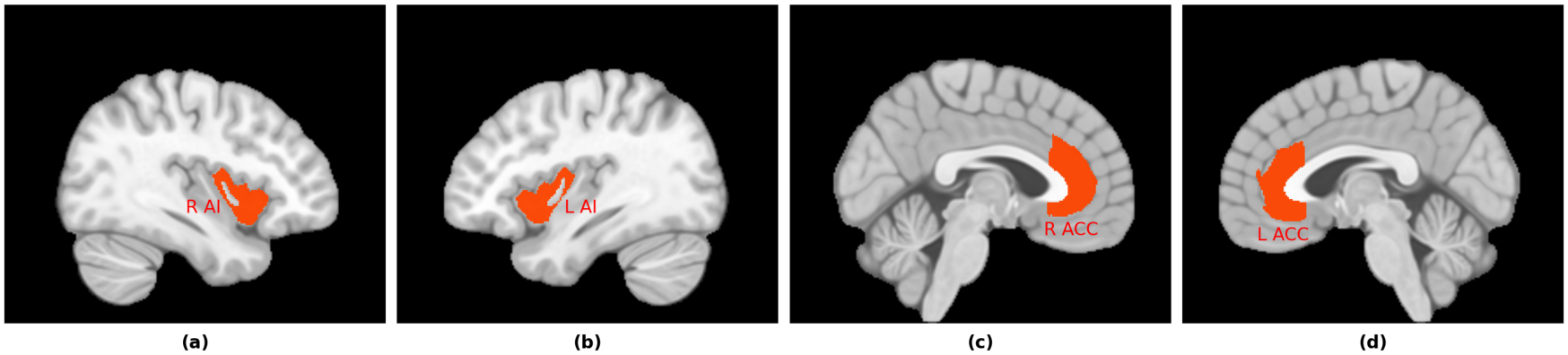
Anatomical visualization of the four regions of interest within the salience network (SN): (a) right anterior insula (R AI), (b) left anterior insula (L AI), (c) right anterior cingulate cortex (R ACC), and (d) left anterior cingulate cortex (L ACC).

**Figure 2.**
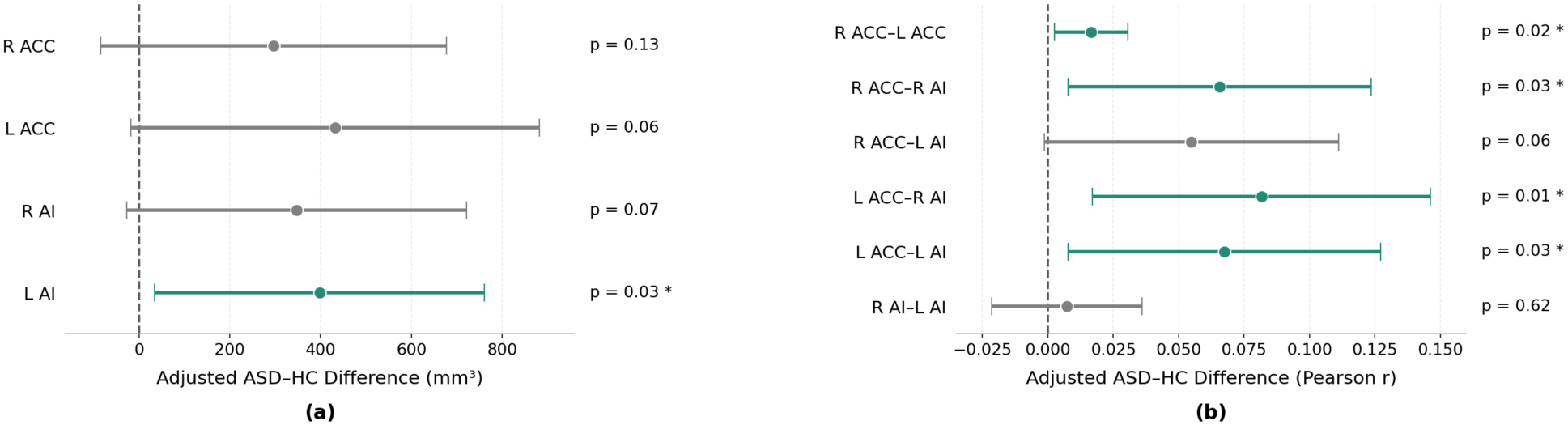
Covariate-adjusted group differences in structural and functional features of the SN regions between ASD and HC participants. (a) Group differences in sMRI-derived regional volumes. (b) Group differences in rs-fMRI-derived functional connectivity. Circles represent the estimated group differences after controlling for age, sex, and imaging site, and horizontal error bars indicate 95% confidence intervals. Green and gray represent statistically significant and non-significant differences, respectively. Asterisks indicate statistical significance (*p <* 0.05).

**Figure 3.**
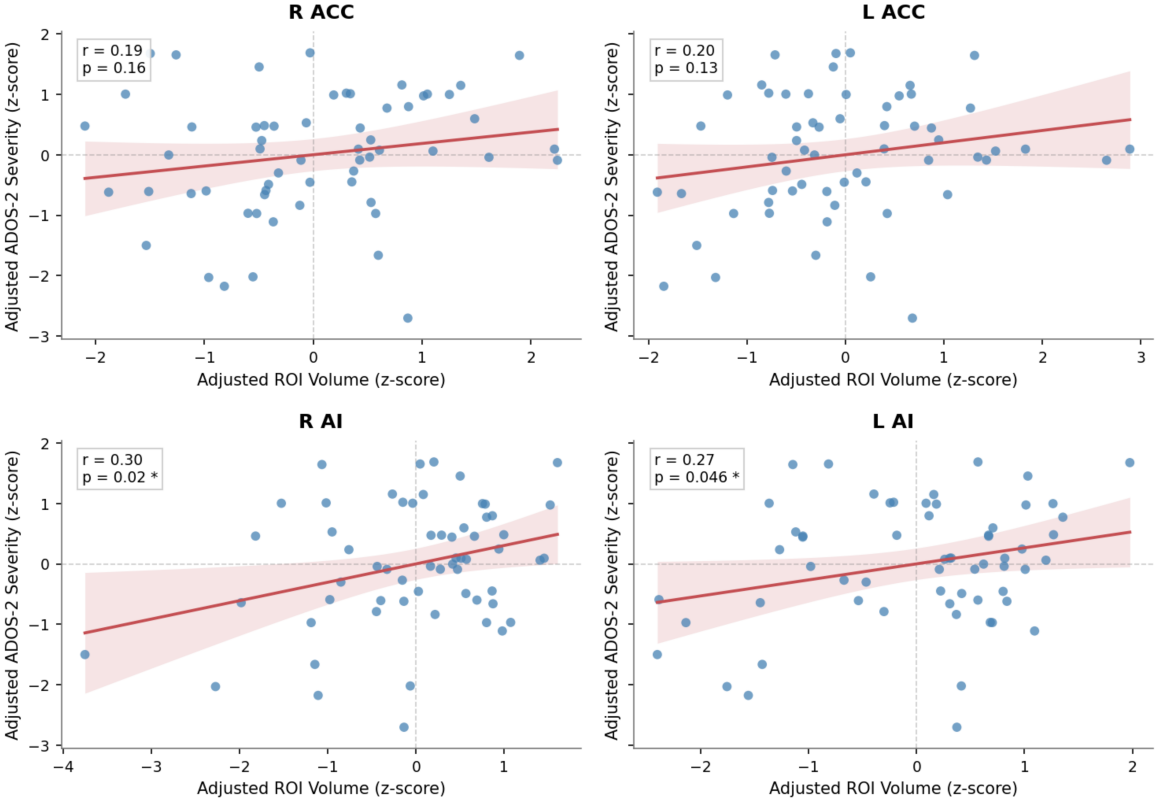
Correlations between regional volumes of the SN and ADOS-2 severity scores in ASD participants after controlling for age, sex, and imaging site. The plotted values represent z-score-standardized residuals obtained from linear regression. Each blue dot represents an individual participant, the red lines represent fitted linear regression lines, and the shaded regions indicate 95% confidence intervals. Asterisks (∗) indicate statistical significance (*p <* 0.05).

### 4.2 Associations Between SN Features and ADOS-2 Severity

To investigate the associations between SN structural and functional characteristics and ASD symptom severity, we performed correlation analysis between sMRI derived regional volumes, rs-fMRI derived functional connectivity measures, and ADOS-2 severity scores among participants with ASD. Correlation analyses were performed with adjustments for age, sex and imaging site. **Figures 4** and **5** illustrate the scatter plots to visualize the relationships between individual imaging features and symptom severity after accounting for the specified covariates.

**Figure 4.**
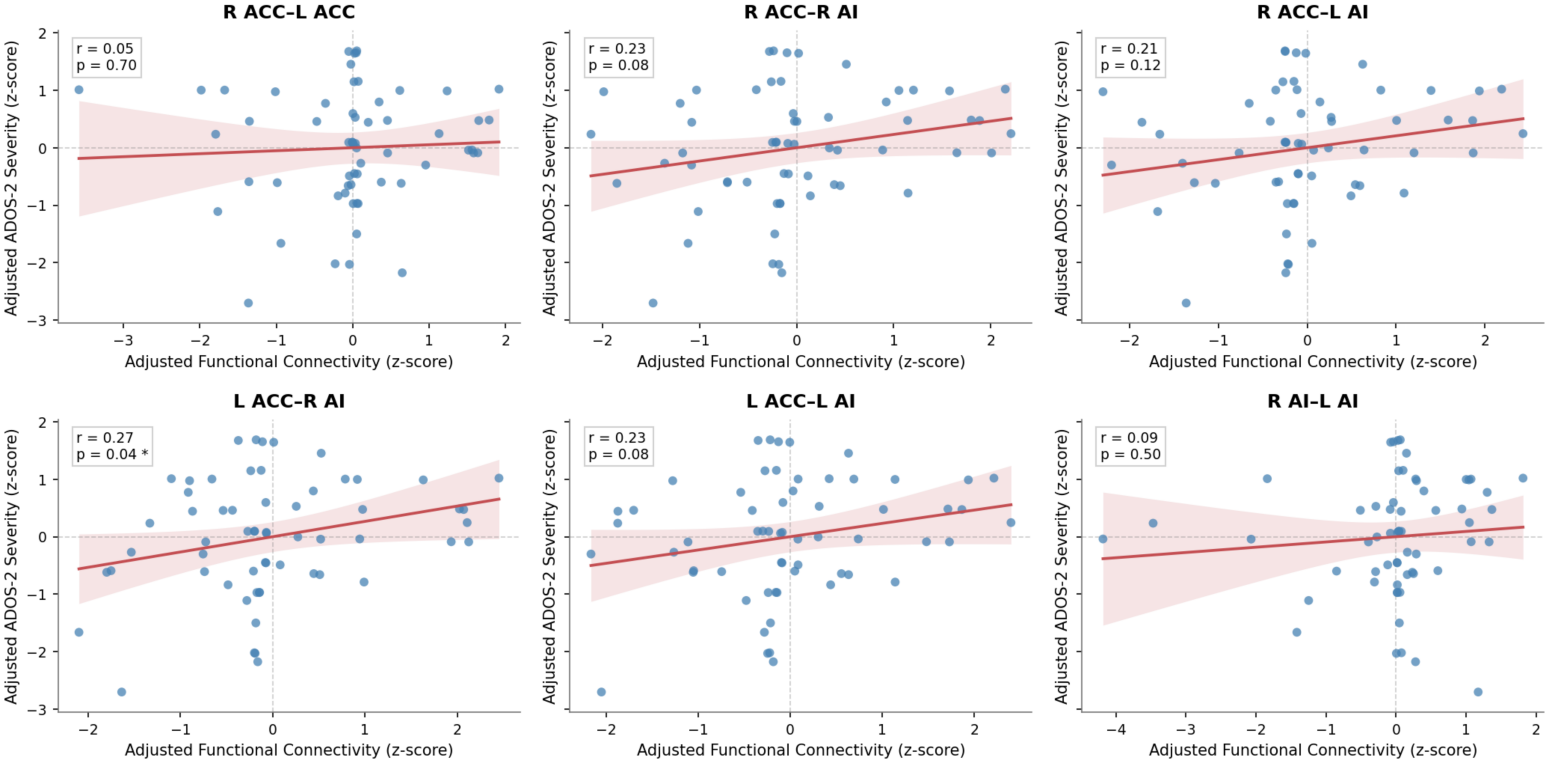
Correlations between functional connectivity within the SN and ADOS-2 severity scores in ASD participants after controlling for age, sex, and imaging site. The plotted values represent z-score-standardized residuals obtained from linear regression. Each blue dot represents an individual participant, the red lines represent fitted linear regression lines, and the shaded regions indicate 95% confidence intervals. Asterisks (∗) indicate statistical significance (*p <* 0.05).

**Figure 5.**
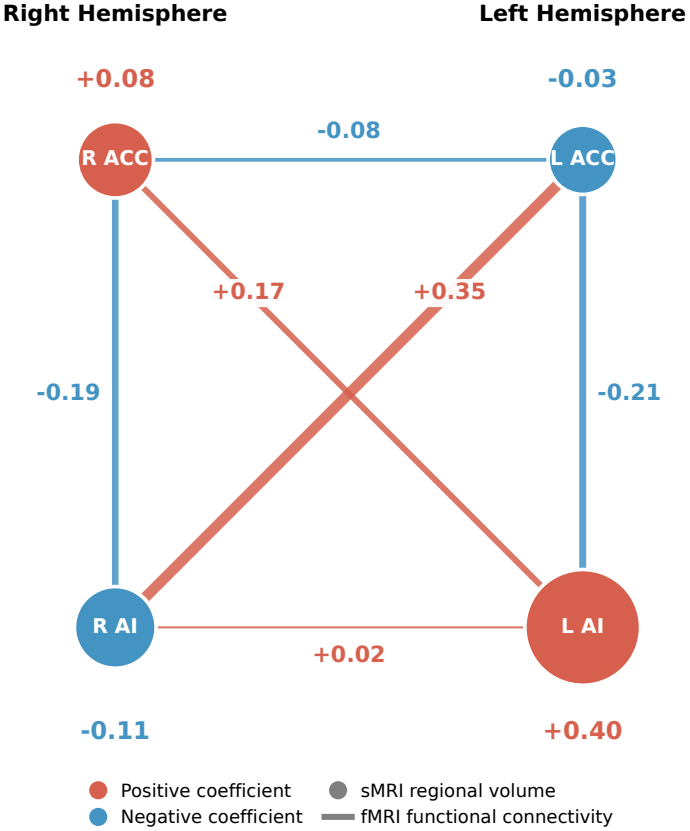
Network representation of structural and functional imaging feature contributions derived from the multimodal CCA–Lasso model for ADOS-2 severity prediction. Nodes represent the four SN regions, and edges represent their functional connections. Node sizes and edge thicknesses are scaled according to the absolute magnitudes of the mean sMRI and fMRI coefficients, respectively. Red and blue indicate positive and negative coefficients, respectively.

The correlation between ADOS-2 severity and SN regional volumes were 0.19 for R ACC, 0.20 for L ACC, 0.30 for R AI, and 0.27 for L AI. Among these regions, R AI (*p* = 0.02) and L AI (*p* = 0.046) volumes exhibited significant positive associations with ADOS-2 severity, whereas R ACC and L ACC volumes did not reach statistical significance. The correlation between ADOS-2 severity and SN functional connectivity features were 0.05 for R ACC–L ACC, 0.23 for R ACC–R AI, 0.21 for R ACC–L AI, 0.27 for L ACC–R AI, 0.23 for L ACC–L AI, and 0.09 for R AI–L AI. Among these features, L ACC–R AI connectivity exhibited statistically significant positive association with ADOS-2 severity (*p* = 0.04). L ACC–L AI and R ACC–R AI also had similar trend associations (*p* = 0.08), whereas bilateral ACC (R ACC–L ACC; *p* = 0.70) and bilateral AI (R AI–L AI; *p* = 0.50) connectivity patterns showed highly insignificant relationships with ADOS-2 severity.

### 4.3 Predictive Performance

We evaluated the predictive performance of various multimodal fusion approaches that integrate SN structural and functional imaging features for ADOS-2 severity prediction. The performance of early fusion, multiview, and representation-based fusion approaches was systematically compared to identify the most effective strategy for integrating complementary structural and functional information. The predictive performance of the evaluated multimodal fusion approaches is summarized in **Table 1**. Among the evaluated fusion approaches, sMRI-fMRI fusion using CCA combined with Lasso regression achieved the highest averaged OOF test correlation (*r* = 0.40) and was therefore identified as the best-performing model for ADOS-2 severity prediction. This model was subsequently selected for feature contribution analysis to investigate the relative contributions of structural and functional imaging features to ADOS-2 severity prediction.

**Table 1.**
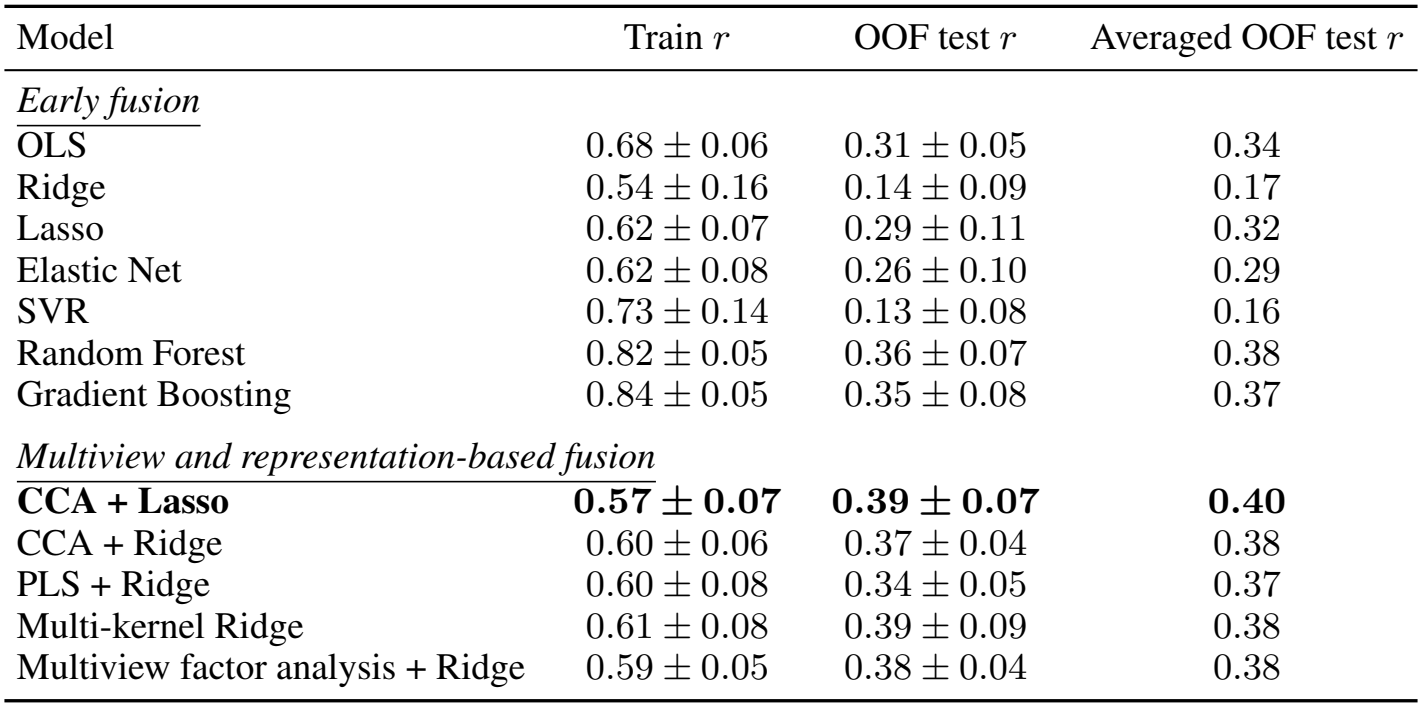
Prediction performance of multimodal sMRI-fMRI fusion approaches for ADOS-2 severity in ASD.

### 4.4 Model Interpretability and Feature Contribution

Feature contribution analysis was performed to examine the relative contributions sMRI regional volumes and fMRI connectivity features to ADOS-2 severity prediction. **Figure 5** illustrates the mean feature coefficients of structural and functional SN features obtained from the multimodal CCA-Lasso framework. Among the structural features, L AI volume exhibited the largest positive mean effective coefficient (0.40), whereas R AI volume exhibited the largest negative coefficient (− 0.11). Among the functional features, L ACC–R AI connectivity exhibited the largest positive coefficient (0.35), whereas L ACC–L AI connectivity exhibited the largest negative coefficient (−0.21). The positive and negative coefficients indicate opposing directions of predictive contributions to ADOS-2 severity within the multimodal framework.

## 5 Discussion

This study investigated structural and functional SN characteristics and their joint contributions to the prediction of ASD symptom severity. We examined covariate-adjusted group differences in structural and functional imaging features between ASD and HC participants. Furthermore, we explored the associations between individual structural and functional imaging features and ADOS-2 severity scores. Subsequently, we evaluated various multimodal data fusion strategies to integrate structural and functional imaging features simultaneously for ADOS-2 severity prediction and investigated the relative contributions of individual imaging features within the multimodal predictive framework.

The covariate-adjusted group comparisons revealed structural and functional differences within the SN regions between ASD and HC participants. Specifically, ASD participants exhibited higher L AI volume and increased functional connectivity across several connections involving the ACC and AI. The increased functional connectivity observed in ASD participants in our study is consistent with previous findings of increased resting-state functional connectivity involving the SN (34) and SN hyperconnectivity in children with ASD (39). The higher L AI volume observed in ASD participants may reflect atypical development of anterior insular morphology, while SN hyperconnectivity may contribute to altered processing of social and emotional stimuli. Given the role of the AI in integrating interoceptive, emotional, and externally salient information (18; 54), these alterations may affect how individuals with ASD identify and respond to salient stimuli.

The partial correlation analysis revealed positive associations between structural and functional SN features and ADOS-2 severity. Among the structural features, R AI and L AI volumes exhibited nominally significant positive correlations, whereas ACC volumes showed relatively weaker associations, suggesting that anterior insular morphology may be more relevant to ASD symptom severity. Given the important role of the AI in socio-emotional processing (54), atypical morphology of this region may reflect alterations in the neural substrates underlying these processes. Among the functional connectivity features, L ACC–R AI connectivity exhibited the strongest association with ADOS-2 severity. The AI and ACC within the SN play important roles in emotional regulation and social behavior (55). Increased functional coupling between these regions may reflect atypical integration of emotional and social information with behavioral responses in ASD. Together, these findings provide a rationale for jointly investigating structural and functional SN characteristics through multimodal fusion to better understand individual variability in ASD symptom severity.

Interestingly, despite group differences in AI morphology and ACC–AI functional connectivity, bilateral AI connectivity neither differed significantly between ASD and HC participants nor showed a significant association with ADOS-2 severity. Previous studies have reported reduced interhemispheric connectivity within the AI (56) and the dorsal and ventral posterior insular subdivisions (57). In contrast, increased bilateral dorsal AI connectivity has been observed during social relative to non-social attentional processing in children with ASD, despite reduced connectivity with other brain systems (58). These inconsistent findings may reflect differences in insular subdivisions, participant characteristics, and functional imaging paradigms. One potential explanation for our findings is compensatory functional regulation, as homeostatic plasticity has been proposed as a mechanism through which neural circuits may compensate for disturbances in excitatory and inhibitory signaling in ASD (59). Given the central role of the AI in salience processing, bilateral AI connectivity may be relatively maintained despite alterations in other SN connections. Alternatively, maintained or enhanced within-network coupling may coexist with weaker interactions with other networks (58). Further research is needed to determine whether this finding reflects compensatory mechanisms, altered network organization, or limited statistical power.

SN had been formerly suggested to have unique neuronal architectures. Von Economo neurons (VENs) are large bipolar neurons predominantly located in the frontoinsular and anterior cingulate cortices (60; 61), which are the key regions of SN. The structural and functional alterations observed within the SN may be related to atypical development and organization of VENs, as these neurons were previously hypothesized to facilitate rapid information transmission underlying socio-emotional processing and behavioral regulation (61). Furthermore, a postmortem study reported a significantly higher ratio of VENs to pyramidal neurons in individuals with ASD compared with control subjects (62). Given the concentration of VENs within the core regions of the SN and their potential involvement in socio-emotional processing, alterations in these neurons may provide a neurobiological explanation for the observed associations of AI morphology and ACC–AI functional connectivity with ADOS-2 severity. Neuroinflammation may represent another potential mechanism underlying SN alterations in ASD. Growing evidence suggests the involvement of neuroinflammatory processes in ASD, particularly alterations in the expression of inflammation-related genes within the ACC (63; 64). Such inflammatory processes may influence neuronal development, organization, and interregional communication, potentially contributing to structural and functional SN alterations. Therefore, further research should focus on jointly investigating VENs alterations and neuroinflammatory biomarkers within the SN regions to better understand their interrelationships and potential contributions to ASD symptom severity.

To predict ADOS-2 severity, several multimodal fusion approaches integrating structural and functional neuroimaging features were evaluated. Predictive performance was assessed using the averaged OOF test correlation as the primary evaluation metric. OOF test correlations were calculated across all 60 participants in each repetition, and participant-level OOF predictions were subsequently averaged across repetitions to reduce the influence of variability arising from different cross-validation partitions. Overall, multiview and representation-based fusion approaches generally achieved higher averaged OOF test correlations than early fusion approaches. Among all the evaluated approaches, CCA combined with Lasso regression achieved the highest averaged OOF test correlation, demonstrating the best predictive performance. The relatively better predictive performance of CCA combined with Lasso regression may be attributed to its ability to extract correlated representations across structural and functional modalities while constraining model complexity through Lasso regularization.

The feature contribution analysis revealed that L AI volume and L ACC–R AI functional connectivity exhibited the largest positive coefficient magnitudes within their respective modalities. Bilateral AI volumes exhibited larger coefficient magnitudes than bilateral ACC volumes, while the four functional connections with the largest coefficient magnitudes involved interactions between the ACC and AI. The presence of both positive and negative coefficients suggests that structural and functional SN features contribute in different directions to ADOS-2 severity prediction when considered jointly. Interestingly, some imaging features exhibited negative coefficients despite their positive partial correlations with ADOS-2 severity, potentially reflecting interdependencies among structural and functional features within the multimodal framework. Furthermore, the positive contributions of L AI volume and L ACC-R AI functional connectivity were consistent with the findings from the covariate-adjusted group comparisons and partial correlation analyses. Together, these findings highlight the potential relevance of anterior insular morphology and anterior cingulate–insular functional connectivity to individual variability in ASD symptom severity.

Several limitations should be considered in this study. First, the relatively small sample size and inclusion of participants from only two imaging sites may limit the generalizability of the findings. Second, correction for multiple comparisons was not performed in the group comparison and partial correlation analyses; therefore, the present methods and results should be considered proof-of-concept and exploratory. Third, the analysis focused on four selected key regions of the SN and may not capture its broader structural and functional organization with other networks. Finally, although repeated nested cross-validation was employed, independent validation in larger cohorts is needed to establish the reproducibility of the predictive performance and feature contributions.

In conclusion, this study investigated the joint contributions of structural and functional SN features to the ASD severity mechanism using various multimodal data fusion approaches. The findings suggest that integrating structural and functional MRI may provide a complementary perspective on SN characteristics associated with ASD processes. These findings highlight anterior insular morphology and anterior cingulate–insular functional connectivity as potential features of interest for further investigation. Although predictive performance was modest, the multimodal framework provides a basis for future studies examining structural–functional relationships in ASD using larger and independent cohorts.

## Data Availability

https://fcon_1000.projects.nitrc.org/indi/abide/abide_II.html

## Acknowledgments

We express our gratitude to the Autism Brain Imaging Data Exchange II (ABIDE-II) initiative and thank all participants, investigators, and contributing institutions for making the data publicly available. The data used in this study are available at https://fcon_1000.projects.nitrc.org/indi/abide/abide_II.html.

